# Costs of a Digital Community Engagement Strategy to Identify and Vaccinate Zero-Dose (ZD) Children Under Five in Kano State, Nigeria

**DOI:** 10.64898/2026.12.22.26371264

**Authors:** Amina Ahmad Kabir Usman Nagogo, Nafisa Sani Nass, Shamsuddeen Sa’ad, Amina Muhammad, Rahimat Abubakar, Shamsuddeen Sani, Salisu Ahmed Ibrahim, Logan Brenzel

**Affiliations:** Datharm, Abuja, Nigeria; National Primary Health Care Development Agency; McKing Consulting Corporation, Atlanta, Georgia, USA; Kano State Primary Health Care Management Board, Kano State, Nigeria; Health economist, Paris, France

**Keywords:** Vaccination Coverage, Pentavalent Vaccine, Immunization Programmes, Community Participation, Mobile Applications, Digital Health, Digital Technology, Costs and Cost Analysis, Health Care Cost, Nigeria

## Abstract

**Background:** The persistent high number of zero-dose (ZD) children in Kano State, Nigeria necessitates strategies that go beyond conventional routine immunization services. Therefore, a digital community engagement platform was implemented. We determined the cost and efficiency of the digital community engagement strategy (DCES) in reaching unvaccinated children.

**Methods:** We conducted a retrospective, bottom-up ingredients-based costing study to estimate the cost of integrating a DCES to the current routine immunization programme in Ungogo, Gabasawa and Kiru Local Government Areas (LGAs) of Kano State. This was done by identification, quantification and valuation of resources during four implementation phases from March 2024 to November 2025. We collected data from Datharm (implementing partner), government managers, immunization providers in four sampled health facilities, and caregivers through interviews and document review to estimate the economic, financial and government costs.

**Result:** The total economic and financial cost of implementing the DCES is USD129,805 and USD68,930 respectively. The economic cost per ZD child identified was USD40.81 while the economic and financial cost per ZD child vaccinated with first dose of Pentavalent vaccine is USD72.06 and USD25.08 respectively. Of these children, 1.6% were aged 24months-5years. Sustaining the platform post-handover would cost the government USD732 per PHC annually.

**Conclusion:** This study addresses a critical gap in global routine immunization and ZD-costing evidence, producing novel metrics such as cost per ZD and other unvaccinated under-five children vaccinated via DCES. These provides information for scale-up and programme considerations for Low- and Middle-Income Countries (LMICs) with demand-side barriers in reaching unvaccinated children.

## BACKGROUND

The widespread use of digital technology in health has the potential to speed up human progress, narrow digital divide and ensure sustainability [1, 2]. One notable evolution of digital technology in healthcare is its application to boost demand generation and access to health services including Primary Health Care (PHC) interventions particularly in low-and-middle-income countries (LMICs) [3–5]. Costing such interventions is therefore paramount for building resilient health systems and providing essential data to support future budgeting in similar settings [6, 7].

Nigeria still has challenges delivering equitable healthcare including routine immunization (RI) services; one of the most cost-effective interventions for improving child health [8]. In one study involving 94 countries, when the value-of-a-statistical-life approach methodology was applied to an immunization programme, the resulting return on investment figures were 51.0 between 2011–2020 and 52.2 between 2021–2030 [9].

Nigeria also bears one of the world’s highest zero-dose child burdens, with an estimated 2.1 million unvaccinated children in 2023, largely concentrated in the North-West geopolitical zone [10]. Kano State is a major contributor to this burden, driven by a complex interplay of low service utilisation, geographic inequity, and persistent vaccine hesitancy [11]. Zero-dose (ZD) children are defined as those aged 12–23 months who have not received the first dose of the diphtheria-tetanus-pertussis (DTP)-containing vaccine [12]. Unvaccinated or under-vaccinated older children above the eligible 0–23month routine immunization age group in Nigeria also constitute an immunity gap that contributes to outbreaks, including diphtheria [13] and measles [14]. They are, therefore, an important age group to include in essential or routine national immunization programmes whenever feasible [14]. For operational reasons, this study defines other unvaccinated children under-five years of age as those between more than 6 weeks up years who have not received a DPT-containing vaccine, the first dose of Pentavalent vaccine, (Penta 1). This group includes infants aged >6weeks–11 months, ZD children as defined above, and older unimmunized or under-immunized children without Penta 1 who are >6weeks to 5years.

Reaching these children requires innovative, context-adapted strategies that go beyond routine immunization delivery. Datharm, a social tech organization based in Nigeria that develops and utilizes digital tools for data-driven decision making, implemented a Digital Community Engagement Strategy (DCES) in Kano State as part of the Zero Dose Learning Agenda (ZDLA) programme funded by the Gates Foundation. This strategy uses an innovated digital tool, the Maternal Child Health Track (MCHTrack) platform which builds upon existing structure to strengthen community engagement and provide learning opportunities. It supports tracking of enumerated children eligible for routine immunization (0-23months) and referrals to health facility. This intervention also tracked older children who needed other primary health care services such as treatment of minor ailments or could benefit from reactive or supplemental immunization when applicable.

Continuous Learning within the ZDLA was intentionally embedded using Learning-by-Doing (LxD) methods where learning itself functioned as a core programmatic enabler of the community engagement strategy. This transition was operationalized through an iterative framework consisting of four linked stages (loops): Reflect and Document - Review - React – Redeploy.

### Rationale for a costing study

While there is increasing plans to reduce missed opportunities for vaccinations and the zero-dose burden in Nigeria, critical evidence remains low on the cost of reaching these children [15]. Cost for immunization demand is critical in settings like Kano State where sociocultural barriers are important barriers to immunization uptake [11, 16]. As effectiveness of DCES continue to be measured, estimating financial and economic costs and examining operational challenges provides vital information on efficient planning, advocacy, budgeting and prioritization of strategies to reach ZD children.

Although there is a growing number of studies that estimate the cost of reaching zero-dose children in LMICs, including hard-to-reach areas, there remains a critical gap in micro-level costing that leverage digital tools [17, 18]. Such evidence-based insights are critical in Nigeria as the country aims to expand immunization coverage, strengthen primary health care systems, and transition to sustainable locally sourced health financing while navigating its co-financing transition with Gavi, the vaccine alliance, by 2028 [10, 15].

A study in Democratic Republic of the Congo evaluated cost of applying human-centred design to identify locally adapted strategies for improving childhood immunization coverage. Analysis in the study documented and valued every resource used in the project, minimizing the risk of underestimating the opportunity costs inherent in iterative design processes. Furthermore, reporting costs by predefined activities and categories provided a transparent breakdown of expenditures, giving decision-makers the precise operational insights needed to evaluate the approach’s economic viability [19].

The current study is motivated by three key evidence gaps. First, no primary digital health intervention costing data existed for Kano State or comparable settings in North-West Nigeria. Secondly, global benchmarks such as Portnoy et al. (2025) and Immunization Agenda 2030 (IA2030) projections rely on imputed cross-country regression models [20, 21] Thirdly, this assessment is able to measure costs across different phases of the intervention which is rarely done. Hence, the study directly addresses all three gaps through a rigorous methodology aligned with the ZDLA costing framework [22, 23] and Exemplars of Global Health (EGH) guidance. The primary target audience consists of health economists, immunization programme managers such as those at the National and State Primary Health Care Development Agency/Board, immunization researchers, and fiscal policymakers.

The primary objective of this analysis is to determine the cost efficiency and potential sustainability of Datharm’s DCES for identifying and vaccinating zero-dose children in Kano State, using a phase-specific, primary bottom-up ingredient-based costing approach.

### Intervention Scope and time frame

Between August 2024 and November 2025, Project staff deployed the MCHTrack across 23 facilities in Gabasawa, Ungogo, and Kiru LGAs of Kano State. The platform tracks upcoming vaccinations of previously enumerated children, reminds community mobilizers of due visits, and flags defaulters for direct facility referrals (see Supplementary Figure S1). During the implementation period, a learning-by-doing approach was embedded to enable adaptive management and continuous improvement of user experience.

The DCES was implemented in four phases as follows: 1) The design phase (March-June 2024). 2) Initial roll-out, conducted in July 2024; 3) Ongoing Implementation phase from August 2024 to November 2025; and 4) the LxD phase (May to November 2025. These activities leveraged on existing community engagement strategy in Kano State, were implemented jointly as a bundle but had defining boundaries for costing.

## METHODS

The study adopted two costing perspectives to comprehensively characterize the resource implications of the DCES. First, from the payer perspective, we evaluated three cost categories: economic costs, which capture the full opportunity cost of all human resources regardless of who bears the cost (including market-value shadow wages for government and volunteer health workers); financial costs, which capture actual monetary expenditures incurred by Datharm and the programme; and government costs, which represent the ongoing annual recurrent costs required for the government to sustain the digital platform infrastructure after programme handover (the sustainability floor cost). Second, from the societal perspective, we evaluated the household cost category, which includes the direct and indirect costs borne by caregivers of zero-dose children, such as transport, time (using a proxy opportunity cost of NGN 1,000/hour), and out-of-pocket expenditures.

A bottom-up ingredient-based costing approach for ZDLA was employed [22, 23]. Bottom-up micro-costing approaches are increasingly being used to evaluate immunization costs, with ingredient-based costing methods giving clearer picture to each input cost [18, 24, 25]. The approach involved the identification of all resource inputs (personnel, hardware, software, consumables, transport, training, advocacy and monitoring and evaluation) across each implementation phase. The study evaluated both financial costs (direct expenditures) as well as economic costs which included the value of the opportunity cost of time spent implementing the intervention.

This costing covered period from initial design of interventions in March 2024, through the implementation of interventions until Nov 2025. The costing data was however collected retrospectively, and the information documented between March 2025 to December 2025.

A total of 66 female community mobilizers were involved in programme implementation and used tablets given for data collection and tracking except for mobilizers reporting to the two facilities in Kiru LGA who relied on personal smart phones. Information was collected from 17 health personnel across the four sampled PHCs, 33 LGA staff, 10 State Immunization Officers and 33 Datharm programme staff.

The study estimated the economic cost of the DCES across all four implementation phases (Design, Initial Roll-Out, Ongoing Implementation, and Learning-by-Doing), distinguishing between financial costs and opportunity costs, from both the programme and government dimension. The design phase lasted four months and started after launching stakeholder co-creation of the intervention, and covered all inputs including staff time, supplies, travel, meetings, and cost of engaging consultants. A one-month roll-out phase covered the period when interventions are actively deployed in facilities or communities. It included initial setup expenses such as printing tools, running early training sessions, and travel. An ongoing implementation phase lasting 15 months accounted for ongoing costs as healthcare workers, and agency staff support, review meetings and monitoring. The embedded (LxD) phase which lasted 7 months, **c**aptured expenses tied to human-centered adaptive management and continuous learning processes [23].

Data collection was conducted across four purposively sampled primary health care (PHC) facilities, with results extrapolated based on mean values to the remaining 19 intervention PHCs (a total of 23 health facilities) using a stratified urban/rural approach (Supplementary Table S1). The two sampled urban facilities in Ungogo are both apex health facilities with major cold chain equipment such as freezers serving as central hubs and vaccine distribution points within clusters of PHCs. In Rural Gabasawa, one sampled facility was an apex facility and the other a cascade facility lacking cold chain equipment such as freezers or refrigerators to store vaccines for long-term.

Exit interviews were conducted with 16 purposively selected caregivers of children who had just been vaccinated (four per facility). Face-to-face interviews were also conducted with facility staff after verbal informed consent was obtained to preserve anonymity, using a paper-based interview guide.

Data sources for major primary cost drivers include: Kano State Ministry of Health (SMoH) Consolidated Health Salary Structure (CONHESS) scales, Datharm programme records, payrolls, and timesheets for personnel and labour costs; Datharm financial ledgers, server hosting invoices, hardware purchase receipts, and training expenditure records for digital infrastructure and technology; fuel invoices, receipts for transport allowances, and caregiver exit interviews for household costs.

Costs were analyzed using Microsoft Excel Version 16.101 (25091314). To estimate costs for the entire intervention area of 23 PHCs, the mean values from the four sampled PHCs were extrapolated based on a rural/urban stratification.

Health care worker opportunity costs were calculated using Government of Nigeria pay scales [26]. Proportions of time spent on ZD-related activities were derived from time-use surveys conducted at sampled PHCs. In addition, the time spent by the research team was tracked and monthly salary rates applied.

Capital items such as computer hardware were annualized over a 3-year period and depreciated using an interest rate of 3%. Software was annualized over a 5-year period in accordance with local regulatory guidelines. An exchange rate of 1,450 Nigeria Naira to 1 USD was used in the analysis [26].

### Ethical Consideration

Ethical approval for the parent study was obtained from the Kano State Ministry of Health Research Ethics Committee (SHREC/2024/5051). All participants provided verbal informed consent and to ensure confidentiality, data obtained from participants were de-identified. Data-protection protocols were ensured throughout the collection and analysis of this study, including role-based platform access, password-protected databases, and secure, encrypted server storage.

## RESULTS

Across the 23 monitored PHC facilities in all LGAs, the DCES successfully identified and referred a total of 1582 ZD children via the MCHTrack digital platform. For context, ZD children in these results includes all other unvaccinated under-five children as defined in this study. Only 1.6% (26) of these children were 24 months up to 5 years. Of those identified, a total of 896 children were confirmed to have received a DPT-containing vaccine (Penta 1) at a PHC facility resulting in 56.6% resolution rate during the period of implementation. A total of 258,234 vaccine doses (all antigens) were administered at the 23 intervention PHCs during implementation. Because these include doses given to children who were not referred through the DCES, they are reported for context only and are not used as the denominator for DCES unit costs.

The total economic and financial cost of the DCES programme were USD 129,805 and USD 68,930. Across the 27-month period, expenditure varied over time. The average monthly economic costs peaked at $12,472/month, driven primarily by heavy upfront financial expenditure ($9,666/month) over 4 months. While average monthly economic costs dropped to $4,304/month due to lower direct financial spending ($1,498/month), monthly opportunity costs remained steady at $2,806/month reflecting the consistent, month-to-month allocation of existing salaried personnel and shared equipment.

**Figure 1:**
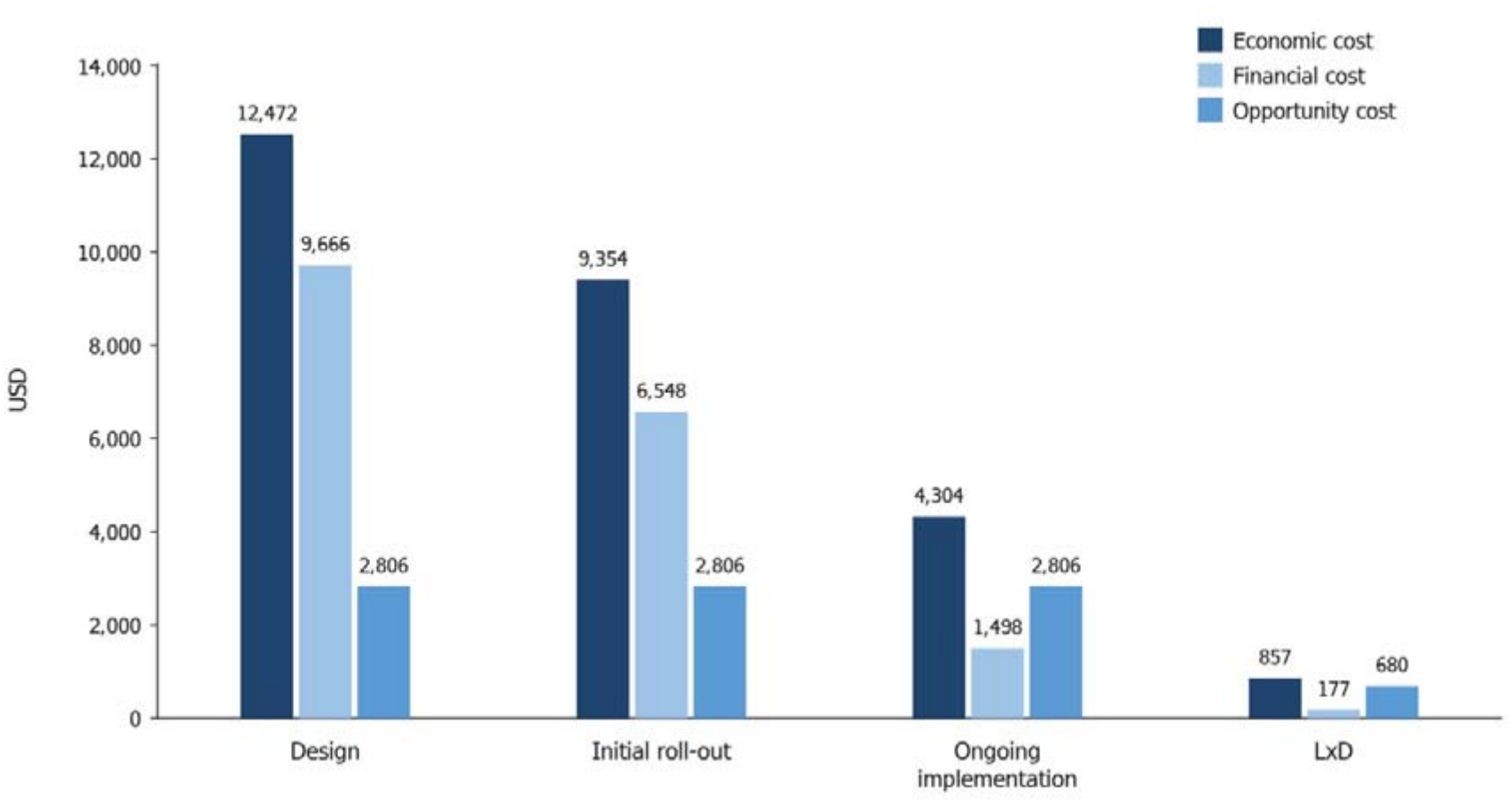

Table 1 shows the total financial cost over the 15-month implementation period is USD 22,474.34 driven primarily by review meetings and Software operating expense. The Design Phase (38.4% of total economic cost) reflects substantial upfront investment in M&E systems, transportation and software capital expenditure. The financial costs can be used for budget planning, donor reporting, and sustainability analysis.

**Table 1:**
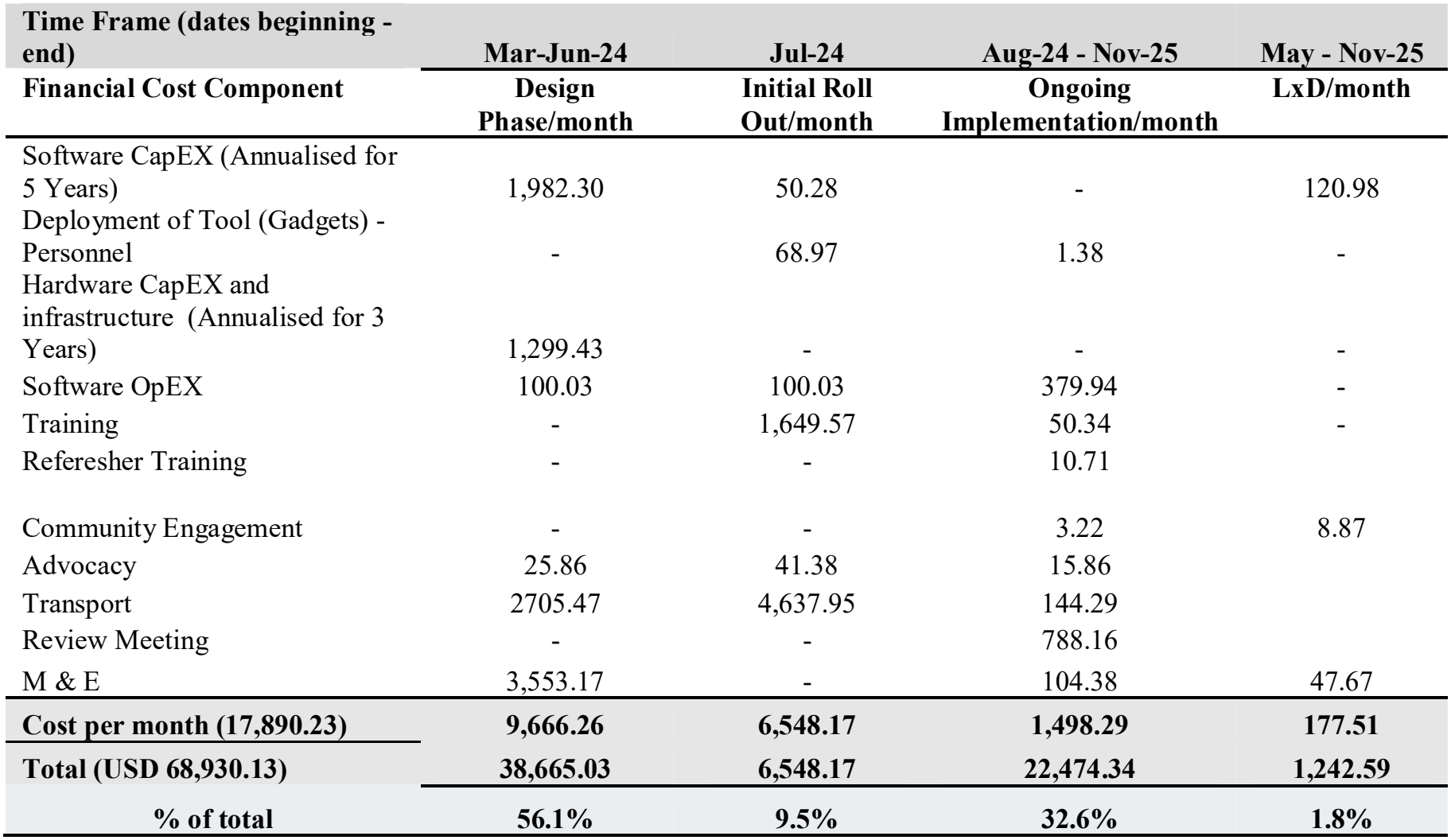
Financial cost of the four phases (USD)

The unit costs (Table 2) measured the efficiency of active identification, referral and vaccination of ZD children. Unit costs for the Ongoing Implementation Phase (the steady-state phase representing mature programme operation) are the primary metrics for programme efficiency assessment and international benchmarking. LxD costs represent systematic programme adaptation and documentation activities.

**Table 2:** Unit cost of programme (Ongoing implementation (OI) and LxD phase)

| **Unit Cost Metric** | **USD** |
|---|---|
| Economic Cost / ZD Child Identified, (OI) | 40.81 |
| Financial Cost / ZD Child Identified, (OI) | 14.21 |
| Economic Cost / ZD Child Vaccinated (Penta 1), (OI) | 72.06 |
| Financial Cost / ZD Vaccinated (Penta 1), (OI) | 25.08 |
| Economic Cost / Dose Administered (All Antigens), (OI) | 0.14 |
| Financial Cost / Dose Administered, (OI) | 0.049 |
| Government Cost / ZD Child Vaccinated (projected), (OI) | 18.79 |
| Government Recurrent Cost / PHC / Year, (OI) | 732 |
| LxD Cost / ZD Child Vaccinated (Penta 1) | 6.70 |
| LxD Cost / LxD Cycle (Loop) | 1,500.19 |
| LxD Cost / PHC, | 260.90 |

### Government Sustainability Cost

The government recurrent cost represents the annual cost required for government to sustain the digital platform infrastructure after Datharm programme handover. This includes server hosting, data connectivity (community mobilizer and facility level), quarterly advocacy (converted in months), and monthly monitoring and supportive supervision (Table 3).

**Table 3:**
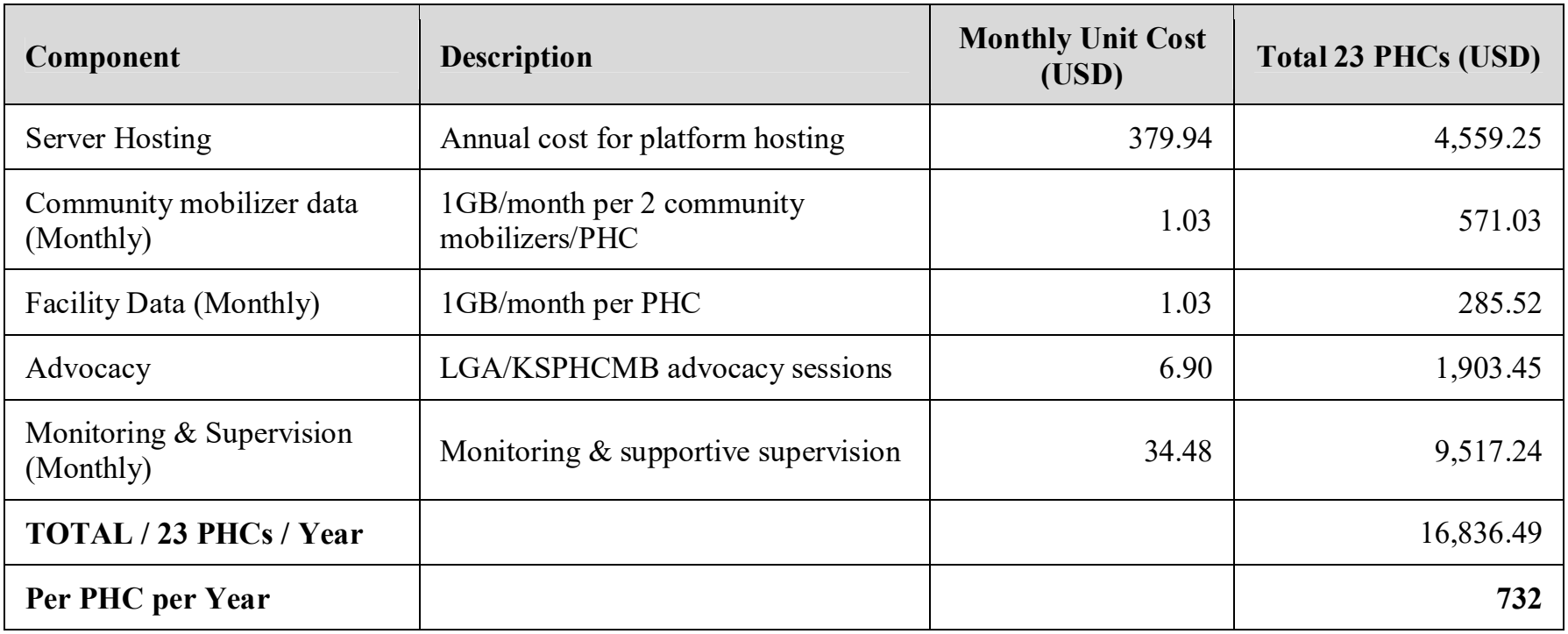
Annual government recurrent cost.

| **Component** | **Description** | **Monthly Unit Cost (USD)** | **Total 23 PHCs (USD)** |
|---|---|---|---|
| Server Hosting | Annual cost for platform hosting | 379.94 | 4,559.25 |
| Community mobilizer data (Monthly) | 1GB/month per 2 community mobilizers/PHC | 1.03 | 571.03 |
| Facility Data (Monthly) | 1GB/month per PHC | 1.03 | 285.52 |
| Advocacy | LGA/KSPHCMB advocacy sessions | 6.90 | 1,903.45 |
| Monitoring & Supervision (Monthly) | Monitoring & supportive supervision | 34.48 | 9,517.24 |
| **TOTAL / 23 PHCs / Year** |  |  | 16,836.49 |
| **Per PHC per Year** |  |  | **732** |

The out-of-pocket expenditures and time costs borne by caregivers of zero-dose children attending PHC facilities or outreach sessions amounted to a median transport cost of USD 0.31 (range: USD 0.00–1.38) per visit. Caregivers spent a median of 2.38 hours (range: 1.08– 7.00 hours) traveling and obtaining vaccinations for a child, against a local income proxy (opportunity cost) of USD 0.69 per hour

## DISCUSSION

This study provides the first comprehensive, bottom-up economic evaluation of a DCES in Kano State, offering empirical evidence from both payer and societal perspectives to demonstrate its cost-efficiency in reaching zero-dose and other unvaccinated under-five children.

### International benchmarks and comparisons with other ZD costing studies

Global benchmarks for reaching zero-dose children are mostly expressed as delivery cost per dose. Studies such as that of Portnoy et al. predicted an average economic delivery cost of USD 9.91 (USD 2.59–27.48) per dose for reaching zero-dose children through routine outreach in LMICs in 2024 [27]. The predicted estimate for Nigeria ($1.43 per dose) does not include the cost of a digital demand-side platform. These benchmarks are therefore not directly comparable with the DCES unit costs. The DCES figures are expressed per child rather than per dose, and they measure the additional demand-side cost of finding a ZD or other unvaccinated under-five child and bringing them for Penta 1, excluding vaccine and most facility service-delivery costs.

The economic cost per ZD or other unvaccinated under-five child vaccinated with Penta 1 (USD 72.06) reflects the high operational cost of finding individual children who have been missed, tracking defaulters and correcting systemic drop outs [15, 28, 29]. Put simply, the DCES adds roughly the cost of a full vaccination course for each missed child it brings to Penta 1, and this is the scale of investment decision-makers should weigh against the value of reaching these children. In fragile or conflict-affected settings, the cost of reaching zero-dose children has been estimated at USD 115–197 per child, reflecting greater logistical complexity, the need to power the cold chain where sessions are prolonged, payment for security where needed, and sustained community engagement to address misinformation and mistrust [28, 29]. The differential between economic cost (USD 72.06) and financial cost (USD 25.08) per ZD child vaccinated a factor of approximately 2.9 times highlights the substantial government and volunteer health worker time contribution that is invisible in programme budgets but essential in programme sustainability. Decisions based solely on financial cost will severely underestimate the true resource burden of the intervention.

The economic and financial cost per zero-dose child reached through a Periodic Intensification of Routine Immunization (PIRI) session in Ethiopia was as low as USD6.65 and USD4.22, respectively in [17]. Costs were related to the number of vaccines delivered, with higher economic costsin some regions. The estimated financial delivery cost for a 10-day immunization campaign in Katsina State was USD 2,290,290 [30] This is equivalent to a financial delivery cost of USD 0.34 per dose. Reaching ZD or other unvaccinated children through large-scale campaigns provides more economies of scale. Our study also showed a relationship between costs and numbers of vaccines delivered. The DCES tracked and identified individually missed children because of the weak demand and uptake of RI services in Kano State [11] and the cost of doing so was higher (up to USD40.81).

In the Ethiopia study, travel allowances, per diems, and staff allowances were the main cost drivers. For the DCES program, implementation review meetings and design-phase monitoring and evaluation (M&E) drove the highest expenses. Like the Ethiopian findings, these DCES costs came primarily from per diems and transportation, especially during the design stage. The cost of the campaign in Katsina State was primarily driven by per diems and allowances. The comparison mainly shows that per diems and allowances are a common cost driver across delivery strategies in Nigeria.

Few studies have evaluated cost of using digital technology to improve demand for routine immunization. A systematic review that included 7 studies showing that digital health interventions were generally cost-effective with one study being cost-saving when a digital intervention was integrated to improve the uptake of vaccination programmes[31]. The median cost of an SMS reminder, for instance, was USD 0.30 per person reached [18]. The recurrent digital cost of the DCES is USD 1.03 per month for each community mobilizer’s data bundle, which supports enumeration, tracking and referral for all the children a mobilizer covers rather than a single reminder.

Implementing the Learning-by-Doing (LxD) approach costs USD 1,500.19 per LxD Cycle, which translates to USD 260.90 per PHC facility. When viewed alongside programmatic outcomes, these unit costs demonstrate a highly efficient investment for reaching previously unimmunized populations as progress matures through repeated learning loops. The average response time from user problem identification to resolution by developers dropped from four weeks pre-LxD to about two weeks during LxD. Platform usability increased (mean ease-of-use-score during LxD using a 5-point Likert Score was 4.1 out of 5) with marked improvement between continuous learning and continuous reflection indicating teams were gathering insights faster [32]. This reflects stronger institutional alignment between learning and real-time action, meaning facilities became more adept resulting in less LxD expenditure. Over time, this maturing feedback loop drives down marginal administrative friction and maximizes use of digital platform in identifying and tracking ZD children.

### Comparison with Government Budget

Kano State continues to sustain primary health care including immunization through increased quarterly funding to the State Primary Health Care Management Board. The proportion of the approved 2026 health sector budget approved and allocated specifically for immunization in the State (all 44 LGAs) was as high as USD2,189,825 [33]. The financial cost of the immunization programme in selected communities with high burden of ZD children in 3 LGAs (6.8% of LGAs) is USD 68,930, equivalent to about 3% of the State’s 2026 immunization allocation. This total covers about 20 months and includes one-off design costs, so the more relevant comparison for ongoing affordability is the annual government recurrent cost of USD 16,836 for the 23 PHC about 0.8% of the annual allocation. The Government also has other sources of funding to support immunization such as the Basic Health Care Provision Fund (BHCPF) through Direct Facility Funding and support from partners and donor agencies making the DCES feasible for the State to implement. One limiting factor may the lack of adequate cash backing for approved budget [34].

### Affordability and Sustainability

To strengthen accountability, Gavi’s Zero-Dose Learning Hub (ZDLH) and its partners created a sub-national scorecard for tracking immunization budgets, accountability, and sustainability. The scorecard is designed to measure performance aimed at increasing and sustaining routine immunization coverage to reach and reduce RI ZD and other unvaccinated under-five children. According to this scorecard, the proportion of the Kano State Primary Health Care Management Board (KSPHCMB) budget quarterly released for PHC (including immunization) activities in Kano State as of 2024 is 10%, an increase of 3 percentage points from the previous year. This showing increasing commitment for PHC and immunization.

Government sustainability of the DCES intervention is feasible at USD 732 per PHC per year, a modest recurrent cost that can be partly financed within existing public allocations to primary health care, notably the Basic Health Care Provision Fund (1% of the Consolidated Revenue Fund), whose National Primary Health Care Development Agency (NPHCDA) Gateway already channels operational funds directly to PHC facilities [35]. This is through Direct Facility Financing, alongside state counterpart funding and LGA PHC budget lines, making the DCES fundable from routine government resources rather than donor financing. Notably, our study showed the differential between economic cost (USD 72.06) and financial cost (USD 25.08) per ZD child vaccinated a factor of approximately 2.9 times highlights the substantial government and volunteer health worker time contribution that is invisible in programme budgets. Decisions based solely on financial cost will severely underestimate the true resource burden of the intervention.

Government’s recurrent cost is equivalent to about USD 0.07 per dose administered at the intervention PHCs which further suggests that sustaining the platform is affordable within routine PHC financing.

### Study Limitations

The following limitations should be considered when interpreting the study results. First, cost data was collected from four sampled PHCs and extrapolated to all 23 PHCs in Kano State using stratified urban/rural means. Within-stratum variation is not fully captured. Figures should be treated as indicative estimates rather than precise per-facility costs. Secondly, the Nigerian Naira experienced significant depreciation between 2024 and 2025. USD equivalents vary by phase and should be interpreted with caution when comparing across phases. The study uses the November 2025 rate (USD 1 = NGN 1,450) as a standardised anchor. Thirdly, the study does not include a routine immunization cost comparator. Incremental costs solely attributable to the DCES cannot be isolated from the broader PHC service delivery cost. A full incremental cost-effectiveness analysis (ICEA) would require a matched control arm. Lastly, caregiver-reported transport and time costs are subject to recall and social desirability bias. The income proxy of NGN 1,000/hour may not adequately capture the full socioeconomic variation across urban and rural caregivers in the study LGAs.

## CONCLUSION

This study addresses a critical gap in global public health literature, establishing the first primary, bottom-up economic and financial costing analysis for a DCES targeting zero-dose and unimmunized children under-five in a lower-middle-income country. While the results support continued implementation, future research must prospectively track whether costs per child fall at a larger scale or rise as remaining missed children become harder to reach, ensuring that outputs are meticulously recorded for every phase. Government stakeholders should consider establishing baseline funding to sustain essential digital health infrastructure in Kano State and other northern states with persistent low immunization demand. This baseline is projected to be highly manageable within existing routine KSPHCMB operational budgets, especially given the infrastructure’s capacity to track and identify numerous ZD children/facility/year. To optimize national resource allocation aligned with IA2030 and Gavi 6.0 targets, a direct comparison to determine the most efficient deployment model would be useful. This independent evaluation should compare digital engagement interventions against traditional community mobilization strategies to establish the most efficient deployment model for Nigeria. Finally, evidence-based interventions addressing community health literacy and demand barriers should be implemented concurrently to improve resolution rates when ZD children are tracked. This will maximize structural efficiencies and lower the broader economic burden per fully vaccinated child.

### What is already known on this topic

- Reaching zero-dose children remains one of the most significant challenges in global immunization efforts especially in low- and middle-income settings.
- Existing immunization costing literature heavily focuses on fixed facility delivery or supplemental campaigns.

### What this study adds

- This study provides a precise bottom-up, ingredient-based costing approach for deploying a digital community engagement strategy to identify and vaccinate zero-dose children under-five in Kano State, Nigeria.
- It establishes the government recurrent cost required to sustain the digital platform infrastructure, offering crucial budgetary benchmarks for policymakers.

## Supporting information

Supplementary Table 1: Implementing LGAs and facilities

Supplementary Figure 1: Use Case Diagram, MCHTrack platform

## Data Availability

All data produced in the present study are available upon reasonable request to the authors

## Declaration of AI Use

A generative AI tool was used by authors solely for language clarity and improve readability of the manuscript. All scientific content including results, analyses, interpretations and conclusions were developed and verified by the authors, who take full responsibility for the final manuscript.

