## Supplementary Table 1: Implementing LGAs and facilities for "Costs of a Digital Community Engagement Strategy to Identify and Vaccinate Zero-Dose (ZD) Children Under Five in Kano State, Nigeria"

| **Local Government Area LGA** | **Implementing facilities** | **Data collection** | **Facility type (Based on vaccine supply chain)** |
| --- | --- | --- | --- |
| UNGOGO (Urban) | Bachirawa Health Clinic | Extrapolation | Apex |
|  | Tudun Fulani Primary Health Centre | Extrapolation | Apex |
|  | Kadawa Basic Health Centre | Extrapolation | Apex |
|  | Rimin Zakara Health Post | Extrapolation | cascade |
|  | Rijiyar Zaki Primary Health Centre | Sampled for primary data collection | Apex |
|  | Dausayi Health Post | Extrapolation | Cascade |
|  | Gayawa Primary Health Centre | Sampled for primary data collection | Apex |
|  | Dankunkuru Health Post | Extrapolation | cascade |
|  | Dalal Primary Health Centre | Extrapolation | cascade |
|  | Rimin Kebe Primary Health Centre | Extrapolation | cascade |
|  | Dantamashe Primary Health Centre | Extrapolation | Apex |
| GABASAWA (Rural) | Joda Health Post | Extrapolation | Cascade |
|  | Warsade Health Post | Sampled for primary data collection | Cascade |
|  | Tsantsi Health Post | Extrapolation | Apex |
|  | Zugachi Primary Health Centre | Extrapolation | Apex |
|  | Mekiya Health Post | Extrapolation | Apex |
|  | Kumbo Health Post | Extrapolation | cascade |
|  | Badawa Health Post | Extrapolation | Cascade |
|  | Mazan Gudu Health Post | Extrapolation | Cascade |
|  | Garin Danga Primary Health Centre | Sampled for primary data collection | Apex |
|  | Doga Health Post | Extrapolation | Cascade |
| KIRU (Rural) | Maraku Primary Health Centre | Extrapolation | Apex |
|  | Mekera Primary Health Centre | Extrapolation | Cascade |

**Table S1: Implementing LGAs and facilities**
