## Supplementary figures and images for "Costs of a Digital Community Engagement Strategy to Identify and Vaccinate Zero-Dose (ZD) Children Under Five in Kano State, Nigeria"

### Supplementary Figure 1: Use Case Diagram, MCHTrack platform

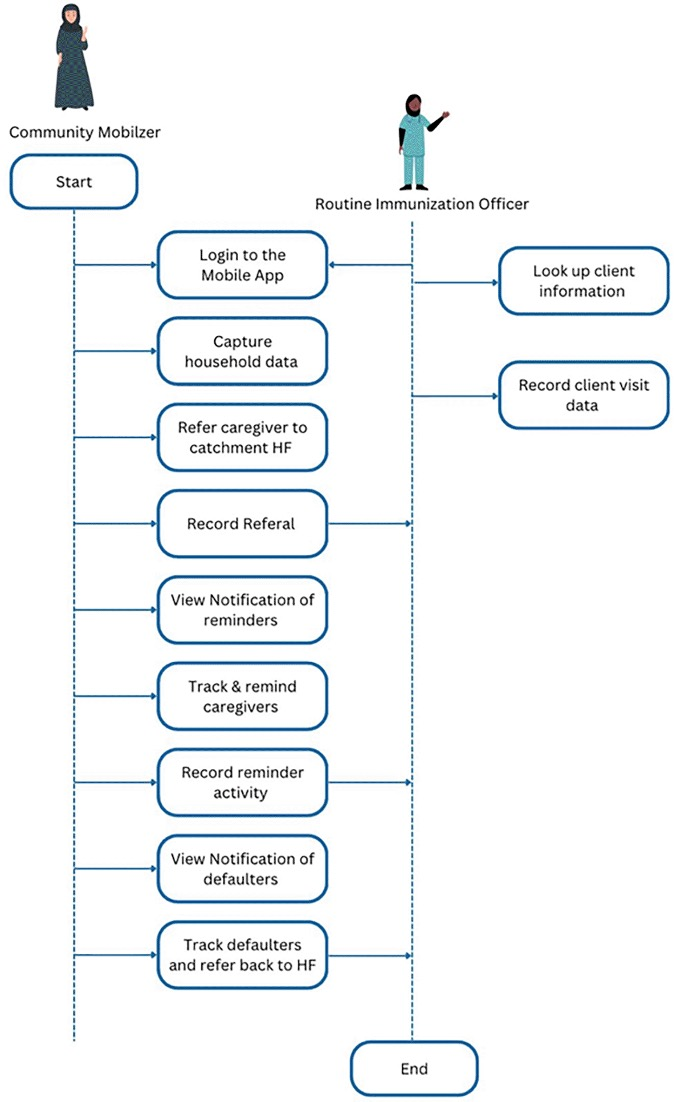
